# Risks and mitigation strategies in Ethiopia’s community-based health insurance program: A national mixed methods assessment

**DOI:** 10.64898/2026.12.29.26371696

**Authors:** Tesfaye Worku, Yamrot Andualem, Adamu Wendimtekahu, Mengistu Ketema, Abebe Dagnew, Amanuel Haileselassie, Addis Tamire, Lisanu Taddesse, Derbe Tadesse, Geremew Tesgera, Wodaje Gietaneh, Hillina Faye, Bereket Habte, Melaku Tesgera, Eden Berihun, Selamyehun Moges, Lamessa Bekele, Fikiru Teshome, Alemayehu Bedhassa, Yihalem Abebe, Tigist Yoseph, Wudalew Tesfaye, Dereje Mengistu, Tilahun Alemu, Wegayhu Tadele, Workie Mitiku, Engeda Abdella

## Abstract

**Objectives:** Community-based health insurance (CBHI) is central to Ethiopia’s universal health coverage strategy for, yet no national assessment of risks to its sustainability exists. This study identified the strategic, financial, operational, and purchasing-related risks facing Ethiopia’s CBHI program and assessed their likelihood, impact, and mitigation priority.

**Methods:** A national cross-sectional mixed-methods study was conducted between October and December 2024 across 10 regions and one city administration. Woreda-level CBHI schemes and paired health facilities were sampled, stratified by region, alongside key informant interviews and focus group discussions with members and non-members. Quantitative data were scored using a 5 by 5 likelihood-impact risk matrix; qualitative data were analyzed thematically.

**Results:** No scheme was rated overall low risk. About 42% of schemes had extreme strategic risk, reflecting the absence of standardized legally grounded risk-management frameworks. Financial risk was most acute: collection efficiency averaged 77% (48% in Somali region), about half of districts had high or extreme risk, and fragmented woreda-level pooling left over one-fifth of districts vulnerable to insolvency despite an aggregate surplus. Operational risk stemmed from understaffing, limited specialization, high turnover, and manual data systems.

**Conclusion:** Strengthening CBHI program in Ethiopia requires institutionalizing legally grounded risk management and audit frameworks, investing in workforce capacity and interoperable digital systems, and reforming provider payment, with priority given to structurally disadvantaged regions. These coordinated programs are essential for CBHI to serve as a durable pathway to universal health coverage in Ethiopia.

## INTRODUCTION

Community-based health insurance (CBHI) is a voluntary, community-driven prepayment mechanism in which members contribute regularly to a shared risk pool that finances their healthcare costs when needed. Grounded in principles of risk sharing, solidarity, and community engagement, CBHI is intended to protect households from catastrophic health expenditure, improve access to care, and strengthen community participation in health system governance.^1,2^ Globally, and particularly across low- and middle-income countries (LMICs), CBHI has been positioned as a transitional strategy towards universal health coverage (UHC), with African and Asian countries adopting the model with heterogeneous results.^3,4^

Ethiopia has pursued an ambitious scale-up of CBHI as part of its health sector financing reforms, achieving substantial enrollment growth through government-led policy support and technical assistance.^5,6^ Despite this progress, Ethiopia’s CBHI scheme continue to face persistent challenges, including uneven enrollment across regions, constrained benefit packages, and unresolved questions about long-run financial sustainability.^7^ Internationally, comparable CBHI programs in Nepal, India, Nigeria, Zimbabwe, Tanzania, and Rwanda have similarly struggled with financial instability, adverse selection, low enrollment, and fragmented risk pooling, even where schemes are considered relatively successful.^8, 9^

A recurring limitation in this literature is its fragmented scope. Most existing studies, in Ethiopia and elsewhere, examine financial sustainability, utilization, or fraud in isolation rather than assessing the full spectrum of interacting strategic, financial, operational and purchasing-related risks within a single analytical framework.^10^ In Ethiopia specifically, no prior study has combined nationally representative quantitative indicators with qualitative evidence from national, regional, and community-level stakeholders to produce a comprehensive risk profile of the CBHI program. This gap constrains the ability of policymakers to prioritize mitigation strategies according to actual risk likelihood and impact, rather than according to the sub-sector in which a given study happened to focus.

This study addresses that gap. Using a national mixed-methods risk assessment commissioned by the Ethiopian Health Insurance Scheme (EHIS) in partnership with the Minister of Health, Minister of Finance, Regional Health Bureaus, and development partners (Clinton Health Access Initiative, UNICEF, and Amref Health Africa), we aimed to: (i) identify the potential risks facing Ethiopia’s CBHI program; (ii) determine the likelihood and impact of these risks using a structured risk-matrix methodology; and (iii) identify context-appropriate mitigation strategies to strengthen program sustainability and support progress toward UHC.

## METHODS

### Study design and setting

A national cross-sectional study employing a convergent mixed-methods design was conducted between October and December 2024 in Ethiopia. The study assessed the implementation, performance, governance, financing, and sustainability of Community-Based Health Insurance (CBHI) schemes at national and subnational levels.

Ethiopia introduced CBHI in 2011 as part of its health financing reforms to improve financial protection and access to essential health services, particularly among rural households and populations working in the informal sector. Following an initial pilot in 13 districts, the program was progressively expanded to other parts of the country.^6^

CBHI schemes operate primarily at the woreda (district) level, mobilizing financial resources through annual household contributions, government subsidies, and targeted subsidies for households unable to pay premiums. Schemes pool these resources to purchase health services from contracted public health facilities. Program implementation involves coordination among the Ethiopian Health Insurance Service (EHIS), regional and district administrations, health and finance authorities, and contracted health facilities.

The assessment covered ten regions and one city administration, representing diverse geographic, socioeconomic, and health service delivery contexts. It examined CBHI implementation across national, regional, district, health facility, and community levels to capture institutional arrangements, operational performance, financial management practices, and stakeholders’ experiences.

Schemes operational for at least two years and active during the study were eligible; those suspended because of insecurity were excluded. For selecting samples, Aga Khan Foundation’s rule of thumb has been adopted.^11^ The rule of thumb for studies on primary health care and antenatal care facilities when selecting health facilities for assessments is to have 10% for units larger than 500. As our eligible schemes are 760 (more than 500), we took 10% sample (76 schemes). Data were obtained from 76 schemes and 76 facilities in ten regions and one city administration. Key informants from the Ministries of Health and Finance, regional health and finance bureaus, EHIS, schemes and facilities were selected purposely until saturation. Separate focus group discussions (FGDs) were held with CBHI members and non-members, selected for diversity in sex, age, and socioeconomic status. The study commenced after getting approval from the relevant ethical committee and consents were also obtained from participants before starting the interviews and discussions.

### Data collection and measures

Trained senior EHIS staff, supervised by the study Technical Working Group with daily data review, used for instruments: a scheme tool abstracting routine data for 2019 - 2023 and capturing risk ratings, a health facility tool, key informant interview (KII) guides and an FGD guide.

Risks were grouped into four categories adapted from the WHO health financing framework: strategic, financial, operational, and purchasing and service delivery (Table 1A) Scheme managers rated 35 items on likelihood (1= rare to 5 = almost certain) and impact (1= negligible to 5= catastrophic). The product of the two gave a risk score, classified as low (1-3), moderate (4-6), high (8-12) or extreme (15-25) (Table 1; Figure 1).

**Figure 1.**
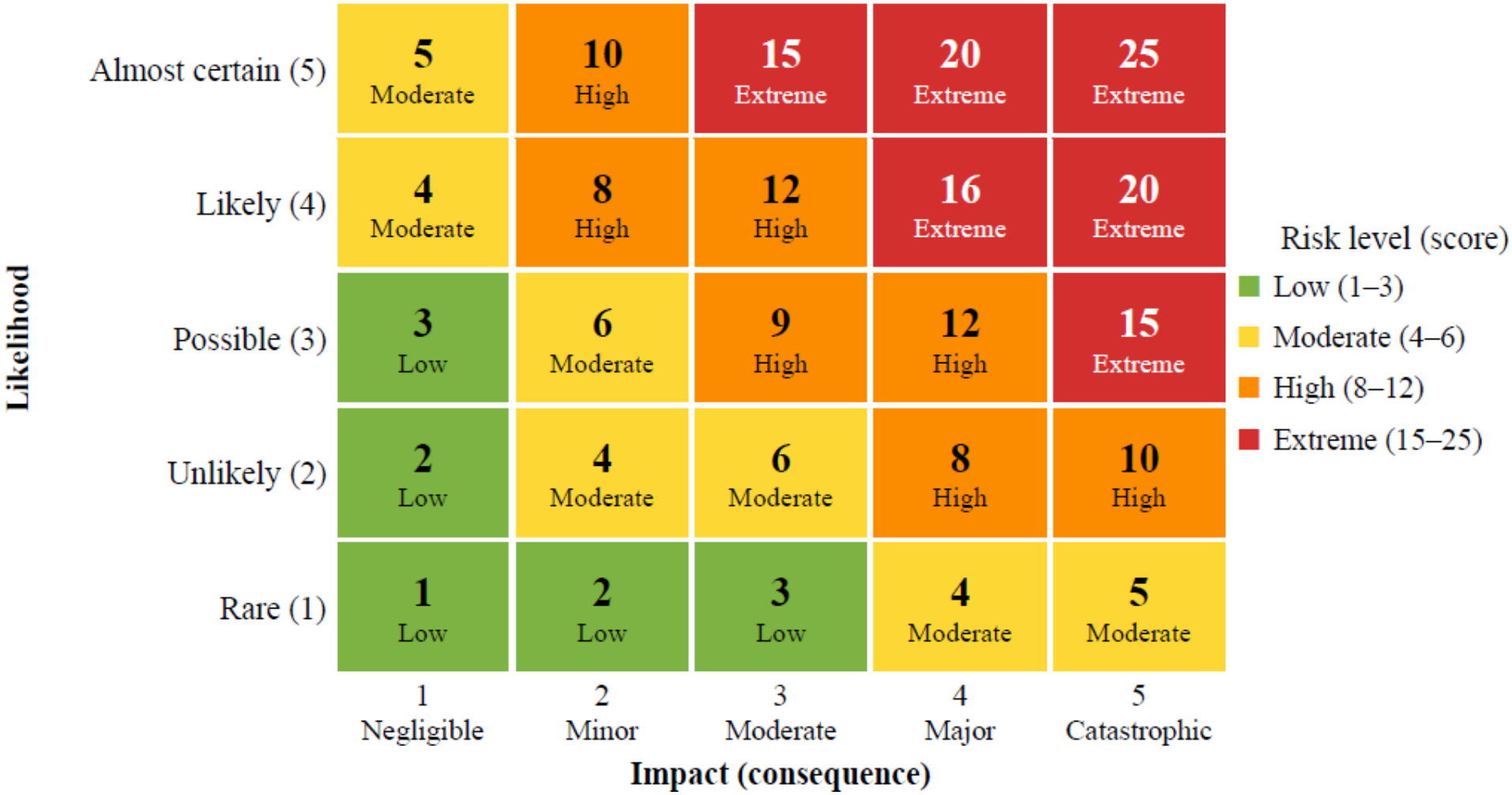
Likelihood–impact risk matrix used to classify CBHI risks.

**Table 1.** Risk categories, sub-categories, scoring, and recommended action.

| **Risk category** |  | **Sub-categories assessed** |  |
|---|---|---|---|
| **Strategic** |  | Strategic plans; legal and policy frameworks; policy consistency and enforcement |  |
| **Financial** |  | Revenue and contribution adequacy; expenditure; auditing; risk pooling; fiscal space |  |
| **Operational** |  | Human resources and skill mix; data management; collection, claims and financial management systems |  |
| **Purchasing and service delivery** |  | Provider contracting; provider payment; quality of health services |  |
| **Score (L × I)** | **Risk level** |  | **Recommended action** |
| 1–3 | Low |  | Accept; minimal action |
| 4–6 | Moderate |  | Reduce; plan cost-effective mitigation |
| 8–12 | High |  | Transfer; immediate response, consider risk sharing |
| 15–25 | Extreme |  | Avoid; urgent action or redesign |

Routine indicators where enrollment rate (enrolled as % of eligible households), renewal rate, revenue collection efficiency (deposited as % of expected amounts), expenditure-to-revenue ratio (ETR), risk-pool size (eligible households per scheme) and visits per insured person. Benchmarks where enrollment < 50% or renewal < 60% (instability), ETR > 90% (insolvency risk), and 2.5 visits per capita per year.

### Analysis

Quantitative data were analyzed descriptively in Microsoft Excel (proportions, means, ratios, and 2019 - 2023 trends). Qualitative data were analyzed thematically in MAXQDA 24 using deductive codes for the four risk categories plus inductive codes. Qualitative data were triangulated with the quantitative findings. Risk assessment, risk scoring and likelihood-impact matrix were assessed and computed the frameworks indicated in Table 1 and Figure 1. Risk was assessed using a comprehensive set of 35 items/factors, each of which was evaluated based on two key dimensions: the likelihood of occurrence and the potential impact on the CBHI schemes.

## RESULTS

### Study profile

The study covered 76 schemes and 76 facilities served by 19 EHIS branches, 60 key informants, and 51 FGD participants (24 members, 27 non-members) in Addis Ababa, Oromia, and Somali (Table 2). Of the 59 informants with profile data, 85% were male, 56% were older than thirty-five years, 86% held a bachelor’s or master’s degree, and 39% had less than five years’ experience.

**Table 2.** Study sample by region.

| **Region** | **EHIS branches** | **CBHI schemes** | **Health facilities** | **KIIs** | **FGD members** | **FGD non-members** |
|---|---|---|---|---|---|---|
| Oromia | 6 | 19 | 19 | 10 | 8 | 8 |
| Amhara | 4 | 19 | 19 | 4 |  |  |
| Afar | 1 | 3 | 3 | 4 |  |  |
| Somali | 1 | 4 | 4 | 5 | 8 | 8 |
| Gambella | 1 | 4 | 4 | 2 |  |  |
| Sidama | 1 | 5 | 5 | 4 |  |  |
| Addis Ababa | 1 | 4 | 4 | 10 | 8 | 11 |
| Central Ethiopia | 1 | 5 | 5 | 4 |  |  |
| South Ethiopia | 1 | 4 | 4 | 7 |  |  |
| Benishangul-Gumuz | 1 | 4 | 4 | 3 |  |  |
| SWEP | 1 | 5 | 5 | 4 |  |  |
| Dire Dawa |  |  |  | 1 |  |  |
| Federal |  |  |  | 2 |  |  |
| **Total** | **19** | **76** | **76** | **60** | **24** | **27** |

***Note:*** KII, key informant interview; FGD, focus group discussion; SWEP, South West Ethiopia Peoples’ Region. Informants by institution: schemes 21, facilities 18, regional health bureaus 8, regional finance bureaus 9, EHIS 2, Ministry of Health 1, Ministry of Finance 1.

### Risks

The national survey identified four major risk categories that threaten the sustainability and effectiveness of the CBHI program as explained below.

#### Strategic risks

This has been depicted under two categories: absence of legal, strategic and policy frameworks, and implementation and translation gaps.

In terms of legal, strategic, and policy frameworks, no region or scheme had a formal risk management strategy, guideline or manual. Risks were identified ad hoc through board meetings, annual reviews and audits, and responses were inconsistent. In terms of implementation and translation, the CBHI program faces significant risks due to fraud, misuse, and gaps in oversight. Informants reported misuse of membership cards, use of services after membership had lapsed and provider overbilling, which were handled administratively rather than through legal provisions. Exempt services such as maternal and child health care are not reimbursed, so facilities absorb these costs from their revolving funds.

*“If there was a proper legal framework, accountability would have been ensured… Currently, we address this through administrative actions*.*”* (Region 01, key informant)

#### Financial risks

The major challenges here were financial strain, inadequate resource mobilization, weak financial management, low member retention, and fragmented risk pooling.

National enrollment rose from 45.6% in 2019 to 68.2% in 2023, and renewal from 78.5% in 2020 to 82.3% in 2023 (Figure 2). Enrollment remained below 50% in Afar (26.1%), Benishangul-Gumuz (41.1%) and Amhara (49.9%), and renewal fell sharply in Amhara (–19 percentage points) and at Addis Ababa (-13). Informants attributed poor retention mainly to poor service quality and medicine shortages.

**Figure 2.**
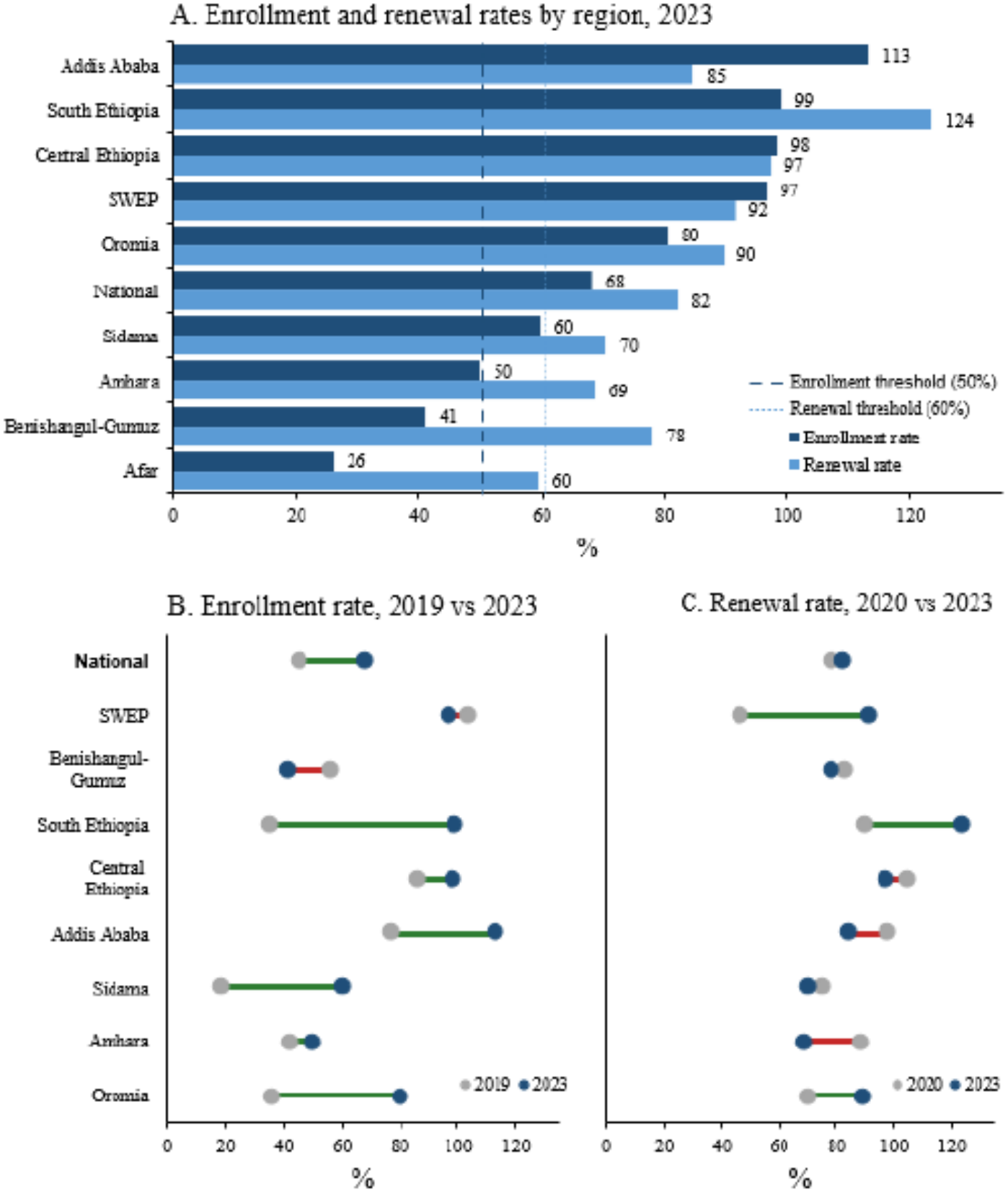
CBHI enrollment and renewal: (A) by Region, 2023, with instability thresholds; (B) enrollment change, 2019-2023; (C) renewal change, 2020-2023.

Collection of member contributions was at or near target in most regions but very low in Somali (48%) and SWEP (27%). Collection of targeted subsidies was weakest in Oromia (54%) and Central Ethiopia (59%) (Figure 3C). Informants reported late and insufficient subsidy transfers, and contributions collected once a year that did not keep pace with inflation.

**Figure 3.**
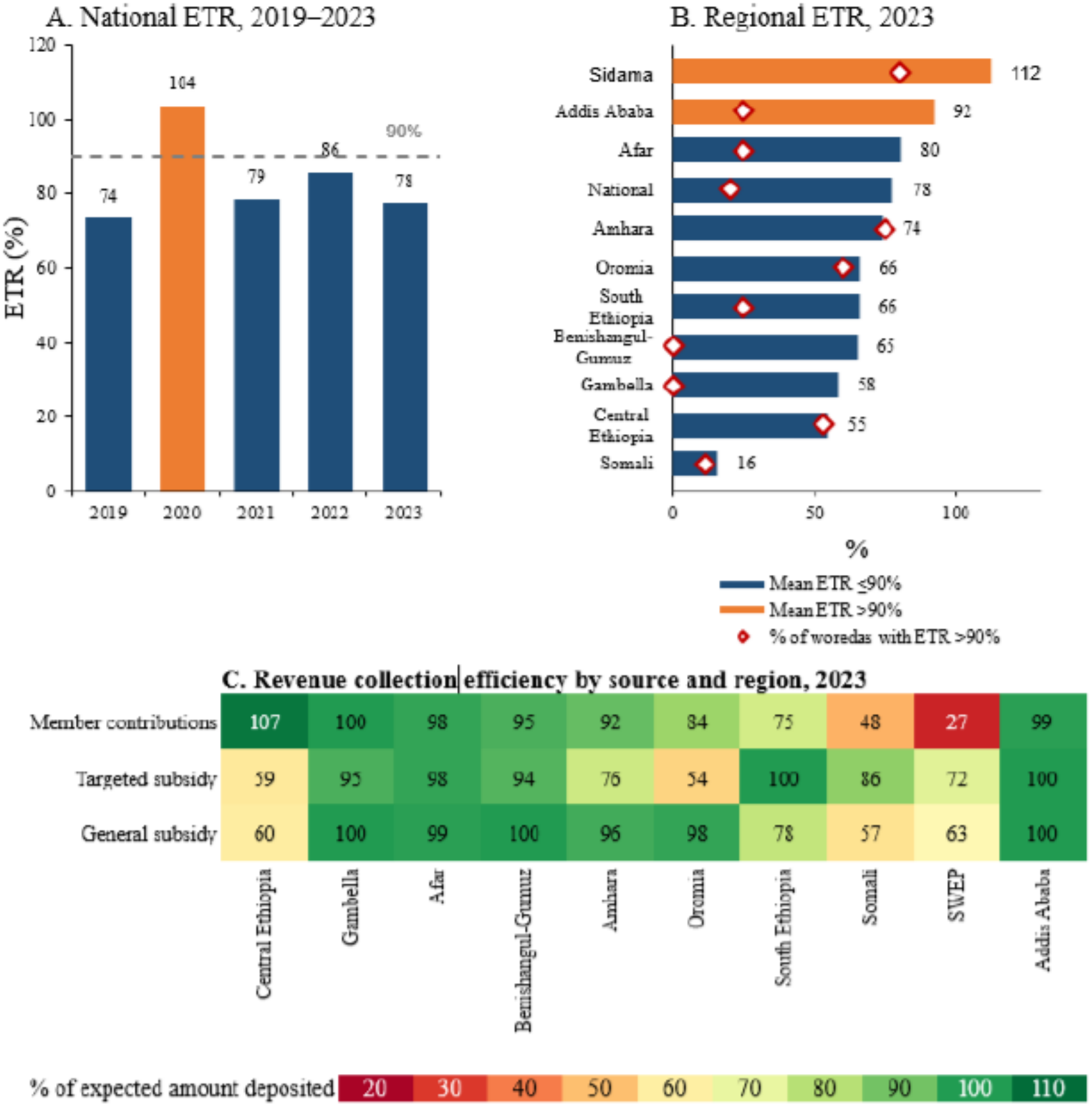
Financial performance: (A) national expenditure-to-revenue ratio (ETR), 2019-2023; (B) regional mean ETR and percentage of woredas with ETR>90%, 2023; (C) revenue collection efficiency by source and region, 2023.

The national Expenditure-to-Revenue ratio (ETR) peaked at 103.8% in 2020 and was 77.7% in 2023. In 2023, Sidama (112.1%) and Addis Ababa (92.0%) exceed 90%, while Somali (15.7%) indicated underutilization (Figure 3A-B). Woreda-level pooling masked deep imbalances: although nationally there was a 22% surplus, 20% of woredas had an ETR above 90%, including 80% of woredas in Sidama, 75% in Amhara, and 60% in Oromia. Pool size ranged from 32,628 eligible households per scheme in Oromia to 8,910 in Gambella. Average audit deficits exceeded 1.2 million birr per scheme in Oromia, and informants described fraudulent claims and weak internal controls.

*“In regions with a smaller household pool, one or two expensive cases can destabilize the entire scheme*.*”* (CBHI scheme key informant)

#### Purchasing and service delivery risks

Strategic purchasing, particularly the contracting of health service providers, is a critical function within health insurance systems. Schemes contracted an average of 9.1 providers, ranging from 18.0 in Addis Ababa to 2.5 in Somali. The share of expenditure going to health centers ranged from 84% in Addis Ababa to 8% in Benshangul-Gumuz, where primary hospitals absorbed 90% (Figure 4A). Medicines accounted for 66% of claims nationally (84% in Oromia). Utilization was 0.88 visits per insured person in 2023, well below 2.5 in every region, and was not aligned with spending: Sidama combined the highest ETR with below-average utilization (Figure 4B).

**Figure 4.**
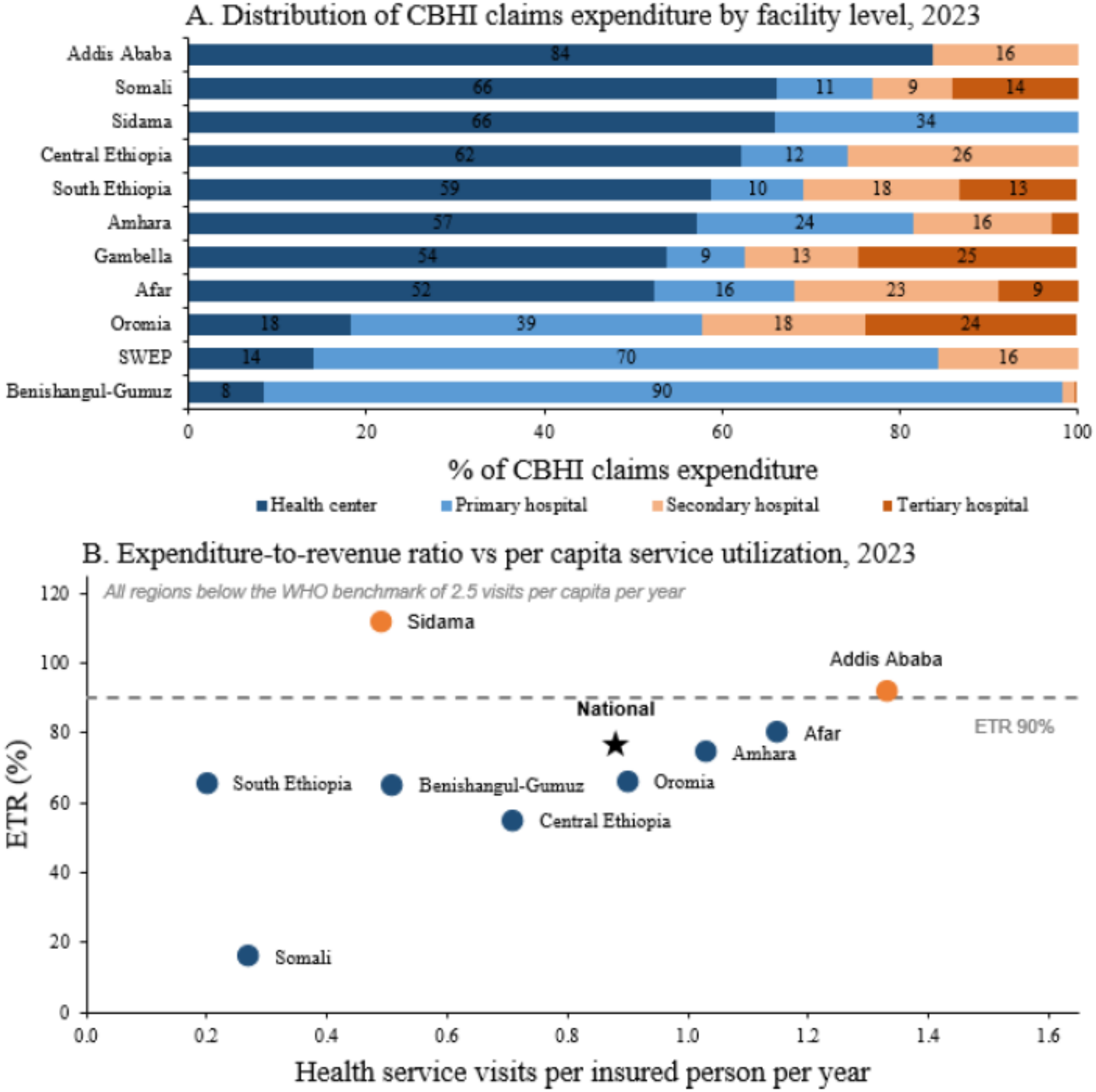
Purchasing and utilization: (A) distribution of claims expenditure by facility level, 2023; (B) ETR versus visits per insured person, 2023 (star, national).

Informants reported medicine shortages, the exclusion of dialysis from the benefit package, reimbursement delays of up to nine months, fraudulent claims and limited audit capacity. FGD participants valued CBHI’s financial protection but reported delays in issuing membership cards and long waits.

“*Paying 1000 birr but receiving services worth only ETB 100 causes dissatisfaction*.” (Region 09, Health Bureau)

#### Operational risks

Operational risks consider staffing levels, organizational structure, professional competencies, and the effectiveness of technology and data management systems. Widespread challenges persist in these regards.

Staff often assume multiple responsibilities, resulting in excessive workloads and reduced service quality. Staffing adequacy is a big challenge. Schemes had filled 82% of the required positions (range 73% in Sidama to 100% in Afar), but informants described approved structures as too small, lacking clinical, finance, and data specialists, and affected by high turnover and scarce training. In terms of technology utilization, many woreda schemes relied on paper records because they had no computers.

“*We need about 65 people we currently have 17*.” (EHIS branch)

### Risk matrix ratings

The likelihood of occurrence of risks and the potential impact on the CBHI schemes are assessed based on a 5 by 5 matrix. No ratings were low risk overall: 24% were moderate, 49% high and 27% extreme (Table 3; Figure 5). Strategic risks had the largest extreme share (42%), followed by operational (28%), financial (27%) and purchasing (25%) risks.

**Figure 5.**
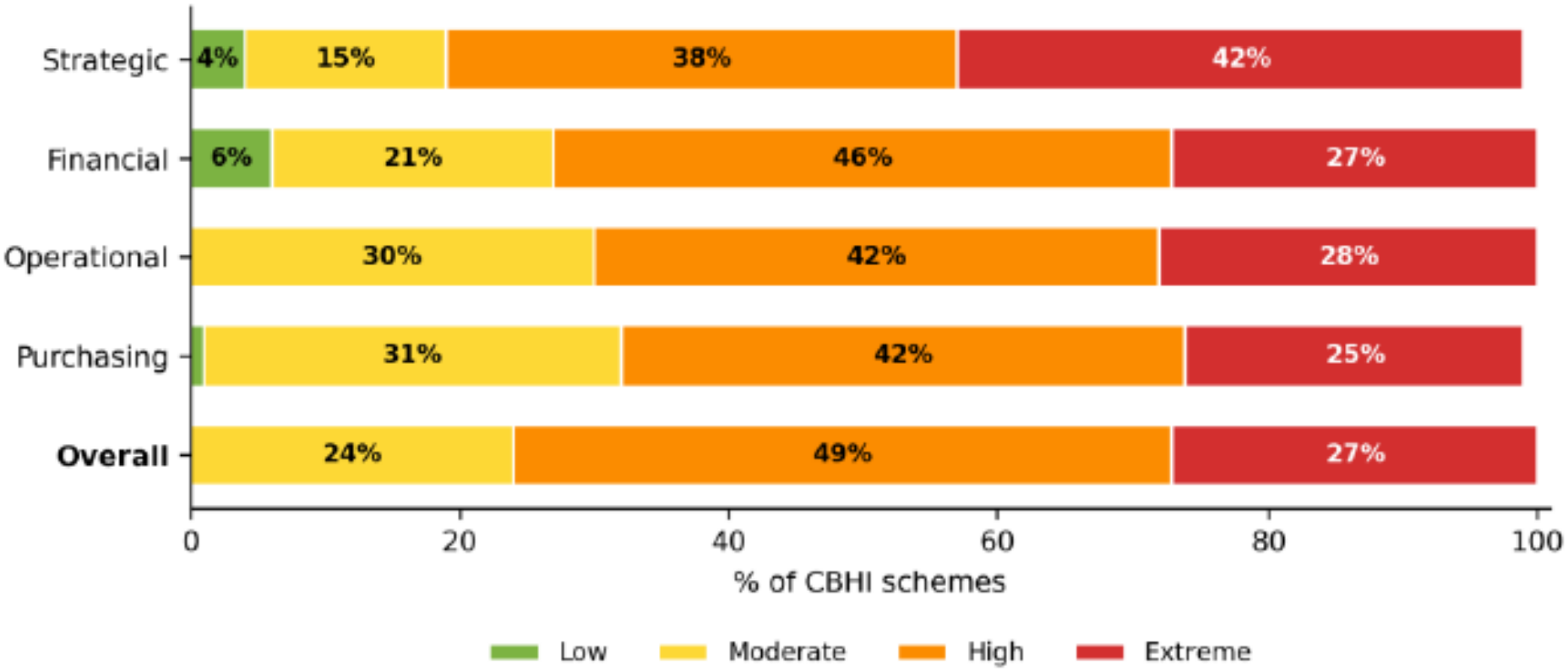
Distribution of CBHI schemes by risk level, by category and overall.

**Table 3.** Overall risk matrix: percentage of scheme ratings by likelihood and impact.

| **Likelihood** | **1<br>Negligible** | **2<br>Minor** | **3<br>Moderate** | **4<br>Major** | **5<br>Catastrophic** |
|---|---|---|---|---|---|
| **Almost certain (5)** | 0% | 0% | 0% | 1% | 0% |
| **Likely (4)** | 0% | 0% | 1% | **20%** | 3% |
| **Possible (3)** | 0% | 6% | **24%** | **17%** | 3% |
| **Unlikely (2)** | 0% | **10%** | 6% | 7% | 0% |
| **Rare (1)** | 0% | 0% | 0% | 0% | 3% |

***Note:*** Shading: green, low; yellow, moderate; orange, high; red, extreme.

Table 4 summarizes the key risks and the mitigation measures proposed by stakeholders.

**Table 4.**
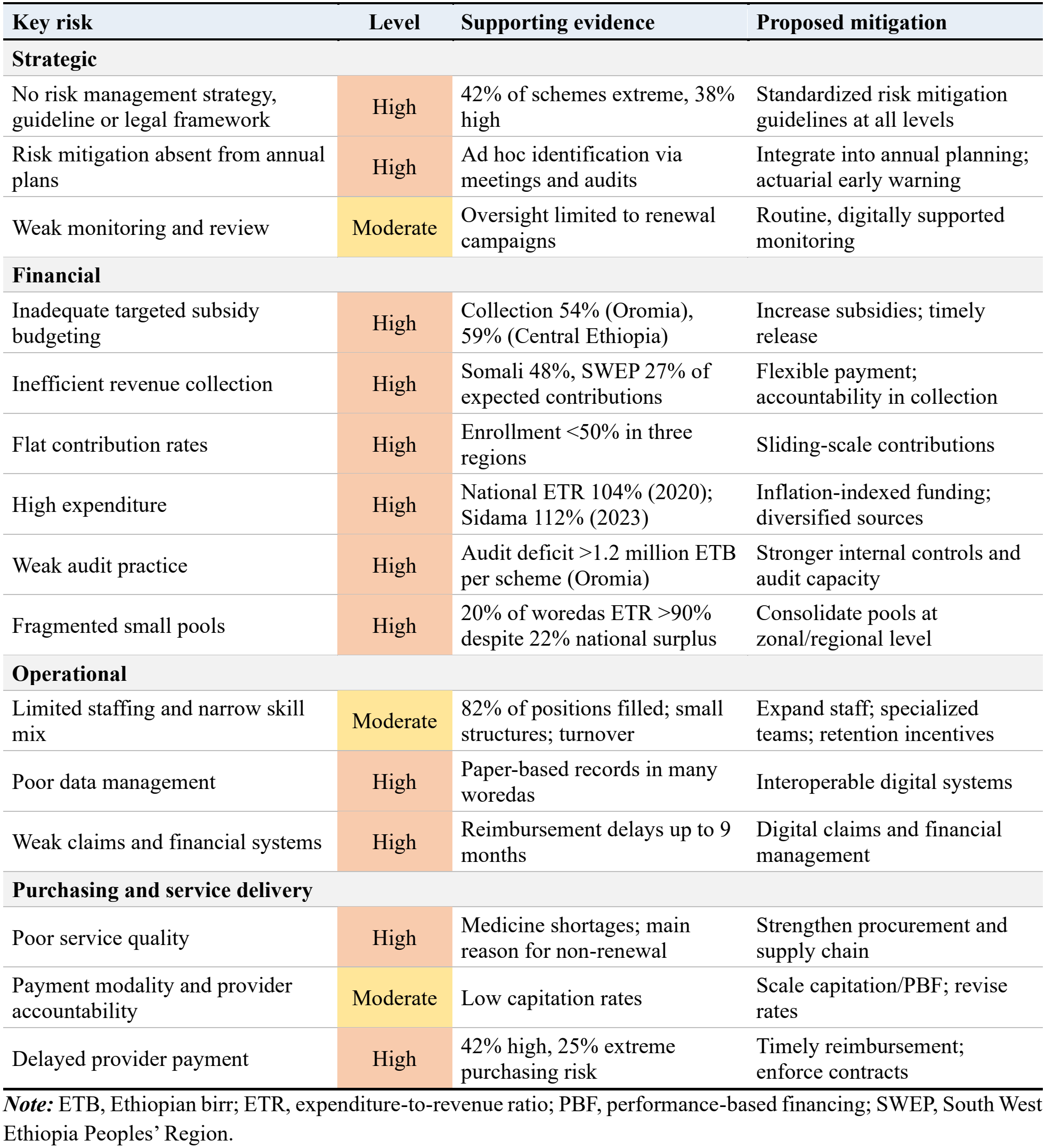
Summary of key risks, risk level, evidence and stakeholder-proposed mitigation.

| **Key risk** | **Level** | **Supporting evidence** | **Proposed mitigation** |
|---|---|---|---|
| **Strategic** |  |  |  |
| No risk management strategy, guideline or legal framework | High | 42% of schemes extreme, 38% high | Standardized risk mitigation guidelines at all levels |
| Risk mitigation absent from annual plans | High | Ad hoc identification via meetings and audits | Integrate into annual planning; actuarial early warning |
| Weak monitoring and review | Moderate | Oversight limited to renewal campaigns | Routine, digitally supported monitoring |
| **Financial** |  |  |  |
| Inadequate targeted subsidy budgeting | High | Collection 54% (Oromia), 59% (Central Ethiopia) | Increase subsidies; timely release |
| Inefficient revenue collection | High | Somali 48%, SWEP 27% of expected contributions | Flexible payment; accountability in collection |
| Flat contribution rates | High | Enrollment <50% in three regions | Sliding-scale contributions |
| High expenditure | High | National ETR 104% (2020); Sidama 112% (2023) | Inflation-indexed funding; diversified sources |
| Weak audit practice | High | Audit deficit >1.2 million ETB per scheme (Oromia) | Stronger internal controls and audit capacity |
| Fragmented small pools | High | 20% of woredas ETR >90% despite 22% national surplus | Consolidate pools at zonal/regional level |
| **Operational** |  |  |  |
| Limited staffing and narrow skill mix | Moderate | 82% of positions filled; small structures; turnover | Expand staff; specialized teams; retention incentives |
| Poor data management | High | Paper-based records in many woredas | Interoperable digital systems |
| Weak claims and financial systems | High | Reimbursement delays up to 9 months | Digital claims and financial management |
| **Purchasing and service delivery** |  |  |  |
| Poor service quality | High | Medicine shortages; main reason for non-renewal | Strengthen procurement and supply chain |
| Payment modality and provider accountability | Moderate | Low capitation rates | Scale capitation/PBF; revise rates |
| Delayed provider payment | High | 42% high, 25% extreme purchasing risk | Timely reimbursement; enforce contracts |

***Note:*** ETB, Ethiopian birr; ETR, expenditure-to-revenue ratio; PBF, performance-based financing; SWEP, South West Ethiopia Peoples’ Region.

## DISCUSSION

This national assessment provides, to our knowledge, the first integrated strategic, financial, operational, and purchasing-related risk profile of Ethiopia’s CBHI program. Three findings merit particular attention.

First, the concentration of financial risk in fragmented, sub-scale risk pools echoes a well-established finding in the international health financing literature: larger, better diversified risk pool are consistently associated with improved financial stability and cross-subsidization capacity.^1,2^ Ethiopia’s continued reliance on woreda-level pooling, despite documented insolvency risk in over one-fifth of districts, suggests that coordination into zonal, regional, or national pools, as has been implemented with mixed success in other African contexts, should be prioritized. ^9^

Second, the operational risks identified (staffing shortfalls, narrow technical skill mix, and reliance on manual data systems) mirror challenges documented in Rwanda, Ghana, and Nigeria, where limited scheme-level capacity as constrained both efficiency and service quality.^12^ The consistent call from key informants for dedicated finance, data, and clinical specialist teams aligns with WHO guidance on health-financing administration and suggests that workforce investment, rather than technology alone, should anchor any digitalization strategy.^13^

Third, purchasing-related risks (particularly delayed reimbursement and an unresolved transition to capitation-based payment) are consistent with evidence for Ghana and Vietnam showing that standardized, performance-linked provider payment mechanisms can improve both service delivery and cost control.^14,15^ Ethiopia’s prolonged capitation pilot suggests that political-economy or implementation barriers, rather than technical design, may be the binding constraint, and this warrant dedicated qualitative follow-up.

These findings should be interpreted in light of some limitations. The cross-sectional design captures a single two months window (late 2024) and cannot establish causal or trained relationships. Some of the utilization and dropout figures discussed draw on secondary literature and should be read as corroborating contexts. Administrative data quality also varies across regions with differing digitalization levels which could differently affect the precision of region-specific estimates.

Notwithstanding these limitations, the consistent clustering of risk scores in the moderate-to-major range across all four domains, corroborated by triangulated qualitative evidence, indicates that Ethiopia’s CBHI program faces systemic rather than isolated vulnerabilities. This supports a comprehensive reform agenda (spanning governance, financing architecture, workforce, and provider payment) rather than domain-specific interventions implemented independently.

## CONCLUSION

Ethiopia’s CBHI program has achieved substantial enrollment growth but faces interlinked strategic, financial, operational, and purchasing-related risks that jointly threaten its sustainability. No scheme assessed was free of elevated risk in at least one domain, and financial risk (driven by fragmented pooling and inadequate revenue mobilization) was the most acute. Reforms should prioritize consolidating risk pools above the woreda level, institutionalizing formal and legally grounded risk-management and audit frameworks, investing in workforce capacity and interoperable digital systems, and reforming provider payment mechanisms, with particular attention to structurally disadvantaged regions such as Afar, Gambella, and Somali. These actions are central to positioning CBHI as a durable vehicle for Ethiopia’s progress toward universal health coverage.

## Data Availability

All data produced in the present study are available upon reasonable request to the authors

## Acknowledgements

The Authors thank the Ministry of Health, Ministry of Finance, regional health and finance bureaus, Ethiopian Public Health Institute, and all regional and woreda-level CBHI coordinators, health facility staff, and community members who participated in this study.

## Contributors

AH, GT, WG and YA conceptualized the study; HF, MT, AB, SM, LB, FT, TY, TA, WM, and EA worked on data curation; HF, BH, WT, DM, and WT undertook formal data analyses; GT, EB, LB, TY, and TA took the investigation duty; GT, HF, BH, and WT dwelled on methodology; AW took project administration task; TW and AW mobilized resources; YA handled software; YA supervised the work; AW and DM took visualization task; WG, AH, BH, MT, SM, FT, AB, WT, WM, and EA wrote the original draft; and MK, AD, AT, LT, and DT reviewed, edited, and refined the draft for submission.

## Patient and public involvement

Patients and/or the public were not involved in the design, or conduct, or reporting or dissemination plans of this research.

## Patient consent for publication

Not applicable.

## Ethics approval

This study was approved by Institutional Review Board at the Ethiopian Public Health Institute (EPHI). Participants gave informed consent to participate in the study before taking part.

## Data availability statement

Data are available upon reasonable request.

## REFERENCES

1 Carrin G, Waelkens MP, Criel B. Community-based health insurance in developing countries: a study of its contribution to the performance of health financing systems. Trop Med Int Health. 2005;10(8):799–811.

2 Mathauer I, Mathivet B, Kutzin J. Community-based health insurance: how can it contribute to progress towards UHC? Geneva: World Health Organization; 2017.

3 Fadlallah R, El-Jardali F, Hemadi N, Morsi R, Abou Samra C, Ahmed A, et al. Barriers and facilitators to the implementation of community-based health insurance schemes in low- and middle-income countries: a systematic review. Int J Equity Health. 2018;17:13.

4 Spaan E, Mathijssen J, Tromp N, McBain F, ten Have A, Baltussen R. The impact of health insurance in Africa and Asia: a systematic review. Bull World Health Organ. 2012;90:685–92.

5 Alemayehu YK, Dessie E, Medhin G, Birhanu N, Hotchkiss DR, Teklu AM, et al. The impact of community-based health insurance on health service utilization and financial risk protection in Ethiopia. BMC Health Serv Res. 2023;26:67.

6 Mulat AK, Mao W, Bharali I, Balkew RB, Yamey G. Scaling up community-based health insurance in Ethiopia: a qualitative study of the benefits and challenges. BMC Health Serv Res. 2022;22(1):473.

7 Bayou FD, Arefaynie M, Tsega Y, Endawkie A, Kebede SD, Kebede N, et al. Effect of community-based health insurance on healthcare services utilization in Ethiopia: a systematic review and meta-analysis. BMC Health Serv Res. 2024;24:1188.

8 Dror DM, Koren R, Ost A, Binnendijk E, Vellakkal S. Health insurance benefit prioritized by low-income clients in India: Three criteria to estimate effectiveness of choice. Soc Sci Med. 2007;64(4):884–896.

9 Eze, P., Ilechukwu, S., Lawani, L.O. Impact of community-based health insurance in low- and middle-income countries: A systematic review and meta-analysis. PloS ONE. 2023; 18(6): e0287600

10 Woldemichael A, Gurara D, Shimeles A. Community-based health insurance and out-of-pocket healthcare spending in Africa: evidence from Rwanda. IZA Discussion Paper No. 9922. 2025;39pp.

11 Aga Khan Foundation. Primary Care Advancement Program: assessing the quality of service. 2nd ed. Washington, DC: The Aga Khan Foundation; 1997.

12 Kusi A, Enemark U, Hansen KS, Asante FA. Refusal to enroll in Ghana’s National Health Insurance Scheme: is affordability the problem? Int J Equity Health. 2015;14:2.

13 World Health Organization. The world health report: health systems financing - the path to universal coverage. Geneva: World Health Organization; 2010.

14 Hsiao WC, Shaw RP, editors. Social health insurance for developing nations. Washington, DC: World Bank Institute; 2007.

15 Yip W, Hsiao W. Non-evidence-based policy: how effective is China’s new cooperative medical scheme in reducing medical impoverishment? Soc Sci Med.2009;68(2):201–9.

